# Duloxetine, but not venlafaxine, inhibits CYP2D6-mediated bioactivation of tramadol in healthy volunteers: a andomised placebo-controlled crossover study

**DOI:** 10.64898/2026.11.28.26369169

**Authors:** Teijo I. Saari, Kari Laine, Tuukka Saarikoski, Janne T. Backman, Mikko Niemi, Pertti J. Neuvonen, Klaus T. Olkkola

## Abstract

**Aim:** Tramadol is O-demethylated via cytochrome P450 (CYP)2D6 to form the active metabolite O-desmethyltramadol (M1). Duloxetine and venlafaxine are commonly prescribed serotonin–noradrenaline reuptake inhibitors that may inhibit CYP2D6. We investigated the effects of duloxetine and venlafaxine on the pharmacokinetics and pharmacological effects of tramadol in healthy volunteers.

**Methods:** Twelve healthy volunteers participated in a andomised, placebo-controlled, three-phase crossover study. Subjects received placebo, duloxetine 30 mg twice daily, or venlafaxine 37.5 mg twice daily for 8 days. On day 7, a single oral dose of tramadol 50 mg was administered. Plasma concentrations of tramadol, M1, and N-desmethyltramadol (M2) were measured for 48 h. Pharmacodynamic effects were assessed using subjective drug effect ratings, the Digit Symbol Substitution Test, and the cold pressor test. Pharmacokinetic variables were analysed using linear mixed-effects models.

**Results:** Duloxetine increased tramadol exposure (AUC_0–∞_ geometric mean ratio [GMR] 1.53, 90% confidence interval [CI] 1.38–1.69) and reduced the M1/tramadol AUC ratio (GMR 0.58, 90% CI 0.52–0.65), indicating inhibition of CYP2D6-mediated bioactivation. Duloxetine also increased the M2/tramadol AUC ratio (GMR 1.90, 90% CI 1.71–2.11). In contrast, venlafaxine had minimal effects on tramadol exposure (AUC_0–∞_ GMR 1.04, 90% CI 0.94–1.15) and the M1-to-tramadol AUC ratio (GMR 0.92, 90% CI 0.83–1.03). No consistent treatment-related differences were observed in pharmacological effects.

**Conclusion:** Duloxetine, but not venlafaxine, increased exposure to parent tramadol and shifted metabolism away from O-demethylation, consistent with CYP2D6-mediated phenoconversion. These findings indicate that commonly prescribed SNRIs differ substantially in their capacity to alter tramadol metabolism.

## INTRODUCTION

Tramadol is a centrally acting analgesic with both opioid and monoaminergic mechanisms (Grond and Sablotzki, 2004; Barakat, 2019). The parent drug inhibits serotonin and noradrenaline reuptake, whereas its O-demethylated metabolite O-desmethyltramadol (M1) has substantially greater affinity for the μ-opioid receptor and contributes importantly to opioid-mediated analgesia (Raffa et al., 1992; Grond and Sablotzki, 2004). Factors that alter tramadol metabolism may change the relative exposure to the parent drug and its active metabolite M1.

Formation of M1 is mediated predominantly by cytochrome P450 2D6 (CYP2D6). CYP2D6 genotype contributes to interindividual variability in tramadol pharmacokinetics and response (Crews et al., 2021). Poor metabolisers form substantially less M1 and are more likely to have inadequate analgesia, whereas ultrarapid metabolisers have greater M1 formation and may be at increased risk of opioid toxicity (Crews et al., 2021). Accordingly, current pharmacogenetic guidance recommends avoiding tramadol in CYP2D6 poor and ultrarapid metabolisers (Crews et al., 2021).

CYP2D6 activity can be affected by concomitant medication. Inhibition of CYP2D6 may cause phenoconversion, resulting in lower metabolic activity than predicted from genotype alone (Shah and Smith, 2015; Nahid and Johnson, 2022). CYP2D6 inhibition can simultaneously increase exposure to parent tramadol and reduce formation of M1. Clinical evidence with paroxetine indicates that CYP2D6 inhibition can alter both tramadol disposition and its pharmacological effects (Laugesen et al., 2005).

Previous clinical drug–drug interaction studies have demonstrated substantial changes in tramadol disposition after inhibition or induction of its metabolic pathways. Rifampicin reduces exposure to both tramadol and M1 through enzyme induction (Saarikoski et al., 2013), whereas terbinafine markedly inhibits CYP2D6-mediated M1 formation (Saarikoski et al., 2015). Ticlopidine increases tramadol exposure through inhibition of O-demethylation together with reduced renal clearance (Hagelberg et al., 2013). More recently, we showed that celecoxib produced only a modest reduction in tramadol bioactivation, whereas etoricoxib had minimal effects (Saarikoski et al., 2026).

Duloxetine and venlafaxine are serotonin–noradrenaline reuptake inhibitors with different effects on CYP2D6 activity. Duloxetine increased desipramine AUC approximately threefold in healthy volunteers and was considered a moderate CYP2D6 inhibitor (Skinner et al., 2003; Knadler et al., 2011). Venlafaxine has shown substantially weaker CYP2D6 inhibition in clinical phenotyping studies (Alfaro et al., 2000; Ereshefsky and Dugan, 2000). Direct comparative clinical data on the effects of duloxetine and venlafaxine on tramadol pharmacokinetics and pharmacological responses are lacking.

Our aim was to study the effects of duloxetine and venlafaxine on the pharmacokinetics and pharmacological effects of orally administered tramadol in healthy volunteers.

## METHODS

### Study Subjects

Twelve healthy non-smoking volunteers were enrolled in this andomised crossover study. All participants were Caucasians of Finnish origin and were determined to be healthy based on medical history, physical examination, routine laboratory testing, and electrocardiography. Urine screening tests for drugs of abuse and pregnancy were negative before each study phase. Participants were instructed to refrain from all prescription and non-prescription medications, herbal products, and grapefruit-containing products during the study period and for at least two weeks before enrolment. Drugs known to inhibit or induce cytochrome P450 enzymes were prohibited for four weeks before participation.

Written informed consent was obtained from all participants before study entry. The study protocol was approved by the Ethics Committee of the Hospital District of Southwest Finland and the Finnish Medicines Agency. The study was conducted in accordance with the Declaration of Helsinki. ClinicalTrials.gov identifier NCT01443520.

### Study Design

The study was conducted as a andomised, placebo-controlled, three-phase crossover trial. Each participant completed three treatment phases separated by washout periods of at least two weeks.

During the placebo phase, participants received matching placebo capsules twice daily for eight days. During the duloxetine phase, participants received duloxetine 30 mg twice daily for eight days. During the venlafaxine phase, participants received venlafaxine 37.5 mg twice daily for eight days. Study medications were administered at 08:00 and 20:00 each day. On day 7 of each treatment phase, participants received a single oral dose of tramadol 50 mg one hour after the morning dose of study medication. Participants fasted overnight before tramadol administration. Standardized meals were served during the study day.

Venous blood samples for determination of plasma concentrations of tramadol, M1, and N-desmethyltramadol (M2) were collected immediately before tramadol administration and at 0.5, 1, 1.5, 2, 3, 4, 5, 6, 8, 10, 12, 24, and 48 h after dosing. Pharmacodynamic assessments were performed immediately before tramadol administration and at 1, 2, 3, 4, 5, 6, 8, 10, and 12 h after dosing. For the control of compliance, plasma duloxetine and venlafaxine concentrations were measured before the administration of challenge doses of tramadol.

### Bioanalytical Methods

Plasma concentrations of tramadol, M1, M2, venlafaxine and duloxetine were determined at the Department of Clinical Pharmacology, University of Helsinki, by liquid chromatography–tandem mass spectrometry (LC-MS/MS) on an API 3000 system (AB Sciex, Toronto, ON, Canada). In both methods, the mass spectrometer was operated in positive multiple reaction monitoring (MRM+) mode with electrospray ionisation.

#### Tramadol and its metabolites

Plasma tramadol, O-desmethyltramadol (M1) and N-desmethyltramadol (M2) concentrations were measured using a modification of a previously described method (Patel et al., 2009; Hagelberg et al., 2013). All plasma samples were prepared by solid-phase extraction. Chromatography was performed on an Atlantis T3 analytical column (2.1 × 100 mm; Waters, Milford, MA, USA) protected by a guard column, using 10 mM ammonium formate with 1 mM trifluoroacetic acid (channel A) and methanol (channel B) as the mobile phase. Before any other pre-analytical step, tramadol-d6 and M1-d6 were added as internal standards to plasma samples, quality control (QC) samples and calibration standards. The ion transitions used for quantification were m/z 264→58 for tramadol, m/z 250→58 for M1, m/z 250→44 for M2, and m/z 270→64 and m/z 256→64 for the internal standards. M1 and M2, which share the same precursor ion, were separated chromatographically. The lower limit of quantification (LLOQ) was 0.10 ng/ml for all three analytes. The inter-day coefficients of variation (CV%, n = 11) were 7.1%, 7.8% and 7.8% for tramadol and 5.8%, 8.1% and 8.8% for M2 at 2, 10 and 100 ng/ml, and 5.4%, 5.8% and 7.0% for M1 at 1.75, 8.75 and 87.5 ng/ml. The inter-day accuracy, expressed as the percentage relative error (RE%) from nominal concentrations, was within ±6% for all analytes.

#### Venlafaxine and duloxetine

Plasma venlafaxine and duloxetine concentrations were determined using an LC-MS/MS method modified from previously published methods [Dutta et al., 2013; Chae et al., 2013]. The LLOQ was 1 ng/ml for both analytes, and the CVs were below 15%. Pretreatment drug concentrations, measured in samples taken immediately before tramadol administration, were used to verify compliance with the study medication.

### Pharmacokinetic Analysis

Pharmacokinetic parameters were determined by noncompartmental analysis using Phoenix WinNonlin software (Certara, Princeton, NJ, USA). The maximum observed plasma concentration (C_max_) and the corresponding time to maximum concentration (t_tmax_) were obtained directly from observed data. Areas under the plasma concentration–time curves from time zero to the last measurable concentration (AUC_0–t_) and extrapolated to infinity (AUC_0–∞_) were calculated using the linear-up/log-down trapezoidal method. The terminal elimination rate constant (λz) was estimated by log-linear regression of the terminal phase, and the elimination half-life (t1/2) was calculated as ln(2)/λz. Apparent oral clearance (CL/F) was calculated as dose/AUC_0–∞_ and apparent volume of distribution during the terminal phase (Vz/F) as (CL/F)/λz.

The primary pharmacokinetic variables were tramadol AUC_0–∞_ and C_max_. Secondary pharmacokinetic variables included corresponding measures for M1 and M2, elimination half-life, and metabolite-to-parent exposure ratios. Relative formation of metabolites was characterised using the ratios AUCM1 / AUC Tramadol and AUCM2 / AUC Tramadol.

### Pharmacodynamic Assessments

Pharmacodynamic effects were evaluated using subjective, psychomotor, and experimental pain assessments. Subjective drug effects were assessed using visual analogue scales. Psychomotor performance was evaluated using the Digit Symbol Substitution Test (DSST). Analgesic effects were assessed using the cold pressor test. Cold pain threshold (CPT) was defined as the time from immersion of the hand into ice water until the first sensation of pain. Pain intensity was recorded at 30 and 60 seconds after immersion using visual analogue scales (CPI30 and CPI60). For each pharmacodynamic endpoint, the area under the effect–time curve from 0 to 12 h (AUEC0–12) was calculated using the linear trapezoidal method.

### CYP2D6 Genotyping

Genomic DNA was extracted from 6 ml whole blood EDTA samples using the Maxwell LEV Blood DNA Kit on a Maxwell 16 Research automated nucleic acid extraction system (Promega, Madison, WI). The samples were genotyped for the CYP2D6*2, *3, *4, *6, *7, *8, *9, *10, *11, *15, *17, *18, *19, *20, *29, *35, *40, and *41 alleles using a custom TaqMan® OpenArray® genotyping plate on a QuantStudio 12K Flex real-time PCR system (Life Technologies, Carlsbad, CA, USA) (Pietarinen et al., 2016, Dicko et al., 2016). The CYP2D6 copy number was determined with the TaqMan® copy number assay Hs00010001_cn targeting exon 9 on the QuantStudio 12K Flex system. Activity scores and CYP2D6 metaboliser status were inferred from the observed genotypes (Gaedigk et al., 2008, Zanger et al., 2004). CYP2D6 genotype data were summarized descriptively. Given the limited number of other than normal CYP2D6 metabolisers, genotype effects were evaluated descriptively only, and no formal covariate or subgroup analyses were performed.

### Statistical Analysis

Pharmacokinetic variables were summarized as arithmetic means with standard deviations and as geometric means where appropriate. t_max_ values are reported as medians and ranges. Pharmacokinetic variables exhibiting log-normal distributions were analysed after logarithmic transformation using linear mixed-effects models. Treatment was included as a fixed effect and subject as a random effect to account for the crossover design. Geometric mean ratios (GMRs) and corresponding 90% confidence intervals (CIs) were estimated for the comparisons duloxetine versus placebo and venlafaxine versus placebo. Pairwise comparisons between treatment phases were adjusted using Tukey’s method.

The primary pharmacokinetic endpoints were tramadol AUC_0–∞_ and C_max_. Secondary pharmacokinetic endpoints included exposure and peak concentration measures of O-desmethyltramadol (M1) and N-desmethyltramadol (M2), elimination half-life, and metabolite-to-parent exposure ratios describing relative O-demethylation and N-demethylation pathways. Relative formation of metabolites was characterised using the metabolite-to-parent AUC_0–∞_ ratios for M1 and M2.

Pharmacodynamic AUEC0–12 variables were analysed after logarithmic transformation using linear mixed-effects models with pretreatment as a fixed effect and subject as a random effect. Geometric mean ratios and corresponding 90% CIs were estimated for duloxetine versus placebo and venlafaxine versus placebo. Pairwise comparisons between treatment phases were adjusted using Tukey’s method. All statistical analyses were performed using R (R Foundation for Statistical Computing, Vienna, Austria). Two-sided p-values less than 0.05 were considered statistically significant.

## RESULTS

### Study participants

Twelve healthy volunteers (8 males and 4 females; age 19–23 years; weight 60–87 kg; body mass index 18.6–25.6 kg/m^2^) completed all three study phases and were included in the pharmacokinetic and pharmacodynamic analyses. The CYP2D6 phenotype distribution consisted of one poor metaboliser, ten normal metabolisers, and one ultrarapid metaboliser. No intermediate metabolisers were identified. Duloxetine and venlafaxine were detectable in plasma in all participants before tramadol administration, with mean (SD) concentrations of 35.4 (14.4) ng/ml and 28.8 (21.4) ng/ml, respectively, supporting compliance with pretreatment.

### Effects on tramadol exposure

Pretreatment with duloxetine increased tramadol exposure compared with placebo. The GMR for tramadol AUC_0–∞_ was 1.53 (90% CI 1.38–1.69), corresponding to mean AUC_0–∞_ values of 1929 ± 521 ng·h·ml⁻¹ and 1298 ± 519 ng·h·ml⁻¹ during the duloxetine and placebo phases, respectively. Similarly, tramadol C_max_ increased with duloxetine pretreatment (GMR 1.26, 90% CI 1.09–1.46). Mean tramadol plasma concentration–time profiles are shown in Figure 1, and pharmacokinetic parameters are summarized in Table 1.

**Figure 1.**
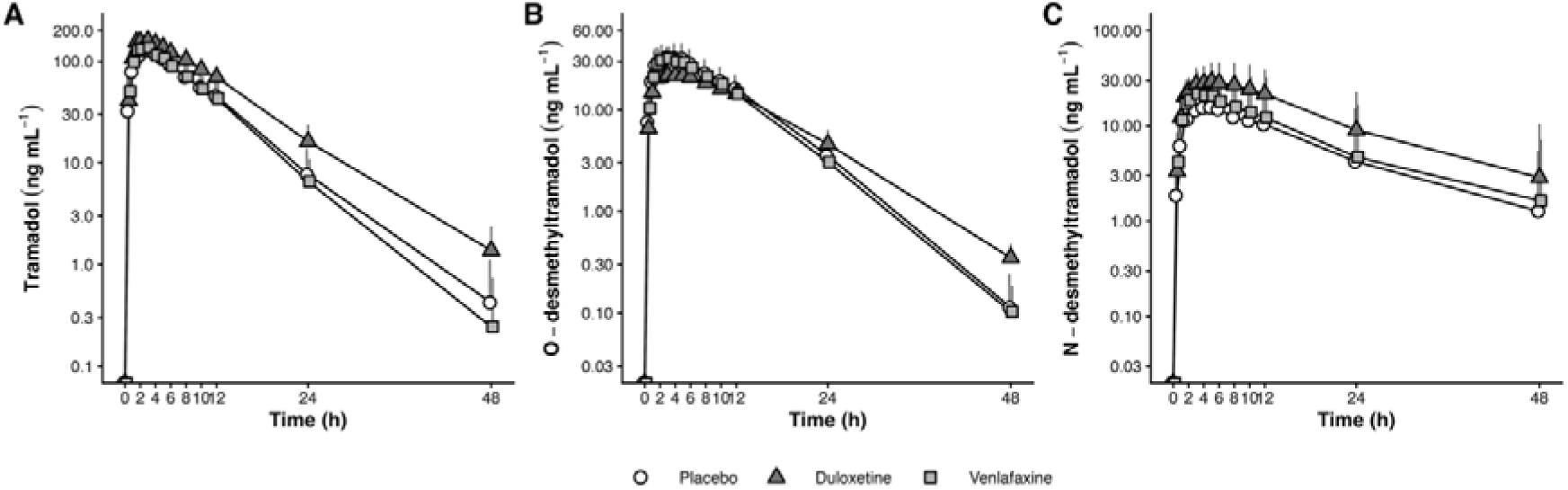
Mean plasma concentration–time profiles of A) tramadol, B) O-desmethyltramadol, and C) N-desmethyltramadol after a single oral dose of tramadol 50 mg during placebo, duloxetine, and venlafaxine pretreatment. Subjects received placebo, duloxetine 30 mg twice daily, or venlafaxine 37.5 mg twice daily for 8 days, with tramadol administered on day 7 of each treatment phase in a andomised crossover design.. Data are arithmetic means with error bars representing one standard deviation.

**Table 1.** Pharmacokinetic parameters of tramadol, O-desmethyltramadol (M1), and N-desmethyltramadol (M2) after a single oral dose of tramadol 50 mg during placebo, duloxetine, and venlafaxine pretreatment.

| **Variable** | **Placebo** | **Duloxetine** | **p value** | **Venlafaxine** | **p value** | **Geometric mean ratio (90% CI)** |  |
|  |  |  |  |  |  | **Duloxetine / Placebo** | **Venlafaxine / Placebo** |
|---|---|---|---|---|---|---|---|
| **Tramadol** |  |  |  |  |  |  |  |
| AUC<sub>0–∞</sub> (ng h ml<sup>−1</sup>) | 1298.40 (518.58) | 1929.08 (521.26) | <0.001 | 1304.32 (352.78) | 0.804 | 1.53 (1.38, 1.69) | 1.04 (0.94, 1.15) |
| C<sub>max</sub> (ng/ml) | 150.68 (34.03) | 188.58 (33.54) | 0.029 | 166.17 (45.64) | 0.549 | 1.26 (1.09, 1.46) | 1.09 (0.95, 1.26) |
| t<sub>1/2</sub> (h) | 4.86 (0.94) | 5.95 (0.93) | <0.001 | 4.65 (0.83) | 0.467 | 1.23 (1.15, 1.30) | 0.96 (0.90, 1.02) |
| t<sub>max</sub> (h) | 1.8 (1.0– 4.0) | 1.8 (1.0– 5.0) |  | 2.0 (0.5– 4.0) |  | - | - |
| CL/F (L/min) | 0.72 (0.24) | 0.47 (0.14) | <0.001 | 0.67 (0.15) | 0.805 | 0.66 (0.59, 0.73) | 0.96 (0.87, 1.07) |
| V<sub>z</sub>/F (L) | 291.33 (74.89) | 232.49 (51.24) | 0.002 | 266.16 (54.78) | 0.326 | 0.80 (0.73, 0.88) | 0.92 (0.84, 1.01) |
| **O-desmethyltramadol (M1)** |  |  |  |  |  |  |  |
| AUC<sub>0–∞</sub> (ng h ml<sup>−1</sup>) | 412.48 (127.01) | 361.02 (87.20) | 0.058 | 386.76 (85.09) | 0.652 | 0.89 (0.82, 0.97) | 0.96 (0.88, 1.04) |
| C<sub>max</sub> (ng/ml) | 39.22 (13.04) | 25.85 (6.49) | <0.001 | 35.92 (11.10) | 0.505 | 0.68 (0.61, 0.76) | 0.93 (0.84, 1.04) |
| t<sub>1/2</sub> (h) | 5.38 (1.10) | 6.54 (0.93) | <0.001 | 5.39 (0.70) | 0.948 | 1.23 (1.14, 1.32) | 1.01 (0.94, 1.09) |
| t<sub>max</sub> (h) | 3.0 (1.5– 5.0) | 2.2 (0.5– 6.0) |  | 2.0 (0.5– 5.0) |  | - | - |
| AUC<sub>m</sub> / AUC<sub>p</sub> | 0.36 (0.12) | 0.20 (0.05) | <0.001 | 0.32 (0.10) | 0.415 | 0.58 (0.52, 0.65) | 0.92 (0.83, 1.03) |
| **N-desmethyltramadol (M2)** |  |  |  |  |  |  |  |
| AUC<sub>0–∞</sub> (ng h ml<sup>−1</sup>) | 309.88 (588.19) | 655.53 (850.73) | <0.001 | 395.86 (714.23) | <0.001 | 2.90 (2.52, 3.32) | 1.42 (1.23, 1.63) |
| C<sub>max</sub> (ng/ml) | 19.65 (15.46) | 33.50 (17.82) | <0.001 | 25.02 (17.00) | 0.003 | 1.86 (1.62, 2.12) | 1.34 (1.17, 1.53) |
| t<sub>1/2</sub> (h) | 6.00 (3.52) | 8.08 (5.32) | <0.001 | 6.12 (4.05) | 0.995 | 1.33 (1.24, 1.42) | 1.00 (0.94, 1.08) |
| t<sub>max</sub> (h) | 2.0 (1.5– 12.0) | 3.0 (1.0– 10.0) |  | 3.0 (0.5– 12.0) |  | - | - |
| AUC<sub>m</sub> / AUC<sub>p</sub> | 0.18 ( 0.22) | 0.30 ( 0.27) | <0.001 | 0.25 ( 0.32) | <0.001 | 1.90 (1.71, 2.11) | 1.36 (1.23, 1.52) |

Pharmacokinetic parameters are presented as arithmetic mean (SD), except for tmax, which is presented as median (range). Geometric mean ratios with 90% confidence intervals (CI) were estimated using linear mixed-effects models. P-values are Tukey-adjusted for pairwise comparisons.
AUC<sub>0–∞</sub>, area under the plasma concentration–time curve from time zero to infinity; AUCm/AUCp, metabolite-to-parent AUC<sub>0–∞</sub> ratio; C<sub>max</sub>, maximum observed plasma concentration; tmax, time to maximum plasma concentration; t1/2, terminal elimination half-life; CL/F, apparent oral clearance; Vz/F, apparent volume of distribution during the terminal phase.

Duloxetine was also associated with a prolonged tramadol elimination half-life, with a GMR for t1/2 of 1.23 (90% CI 1.15–1.30). Apparent oral clearance (CL/F) decreased during duloxetine pretreatment (GMR 0.66, 90% CI 0.59–0.73), whereas apparent volume of distribution (V_z_/F) was lower than during placebo treatment (GMR 0.80, 90% CI 0.73–0.88). In contrast, venlafaxine had little effect on tramadol pharmacokinetics. The GMR for tramadol AUC_0–∞_ was 1.04 (90% CI 0.94–1.15) and for C_max_ 1.09 (90% CI 0.95–1.26) compared with placebo. No meaningful differences were observed in elimination half-life (GMR 0.96, 90% CI 0.90–1.02), apparent oral clearance (GMR 0.96, 90% CI 0.87–1.07), or apparent volume of distribution (GMR 0.92, 90% CI 0.84–1.01). In a direct comparison between the active pretreatments, tramadol AUC_0–∞_ was 47% higher during duloxetine than during venlafaxine pretreatment (GMR 1.47, 90% CI 1.32–1.63; Tukey-adjusted p<0.001).

Individual data according to genotype-predicted CYP2D6 phenotype are presented in Figure 2. The overall pattern of increased tramadol exposure during duloxetine pretreatment was observed across most participants, whereas venlafaxine produced only minor changes in tramadol exposure.

**Figure 2.**
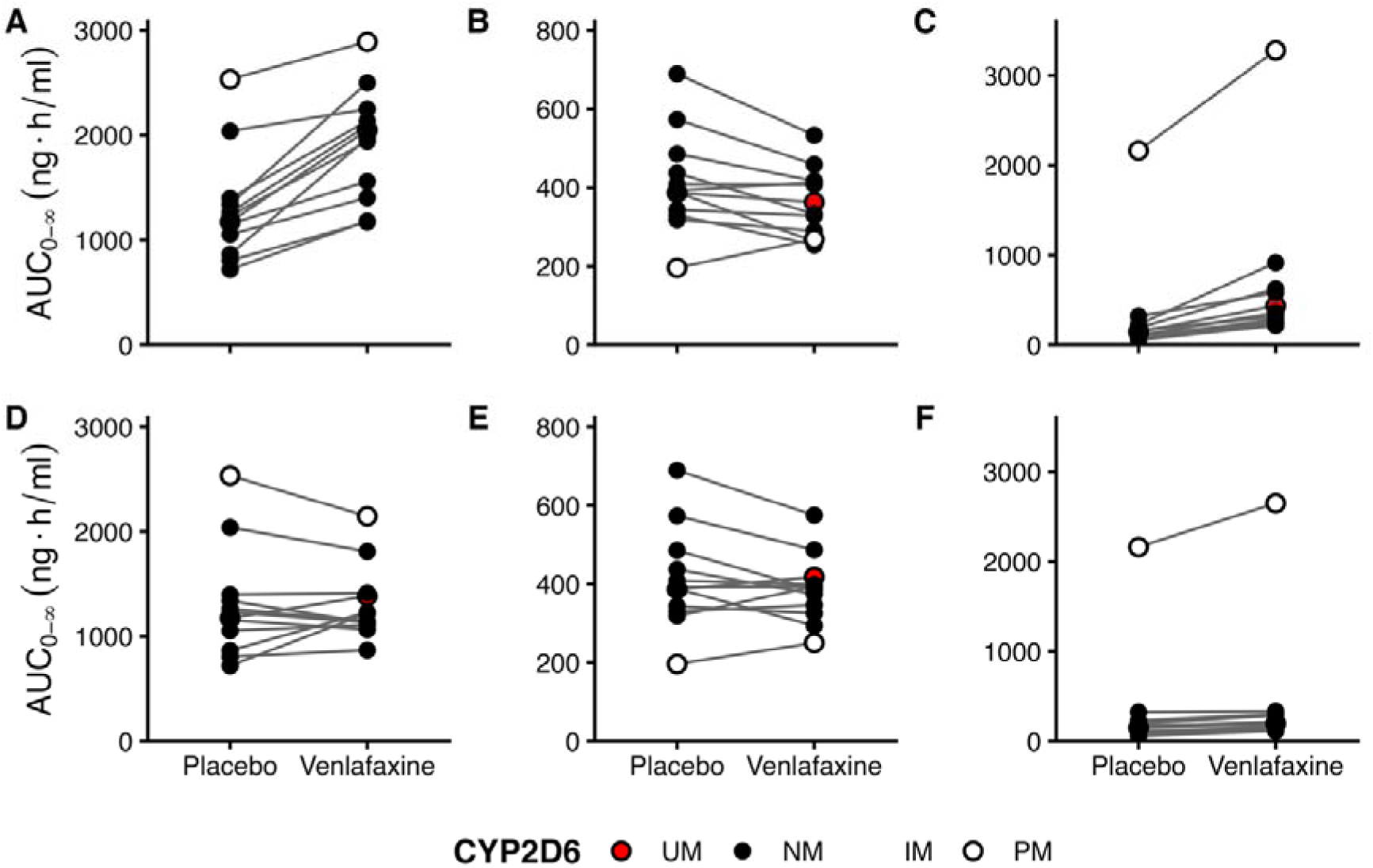
Individual effects of duloxetine and venlafaxine on tramadol and metabolite exposure according to CYP2D6 phenotype. Each line represents one participant. Exposure is shown as AUC_0–∞_ for tramadol (A and D), O-desmethyltramadol (B and E), and N-desmethyltramadol (C and F) during placebo, duloxetine, and venlafaxine pretreatment. Participants are grouped according to CYP2D6 phenotype.

### Effects on CYP2D6-mediated O-demethylation

Pretreatment with duloxetine was associated with reduced formation of M1. Mean plasma concentration–time profiles are shown in Figure 1 and pharmacokinetic parameters in Table 1.

Compared with placebo, duloxetine decreased M1 exposure, with a GMR for AUC_0–∞_ of 0.89 (90% CI 0.82–0.97). Mean AUC_0–∞_ values were 412 ± 127 ng·h·ml⁻¹ during placebo treatment and 361 ± 87 ng·h·ml⁻¹ during duloxetine pretreatment. The reduction was even more pronounced for peak concentrations, with an M1 C_max_ GMR of 0.68 (90% CI 0.61–0.76). Duloxetine also prolonged the elimination half-life of M1 (GMR 1.23, 90% CI 1.14–1.32).

Venlafaxine did not change the pharmacokinetics of M1. Compared with placebo, the GMRs were 0.96 (90% CI 0.88–1.04) for AUC_0–∞_, 0.93 (90% CI 0.84–1.04) for C_max_, and 1.01 (90% CI 0.94–1.09) for t1/2. M1 AUC_0–∞_ did not differ significantly between duloxetine and venlafaxine pretreatments (GMR 0.93, 90% CI 0.86–1.01; Tukey-adjusted p=0.288).

Exploratory genotype-stratified analyses are presented in Figure 2. The reduction in M1 exposure during duloxetine pretreatment was observed in most participants, whereas M1 exposure during venlafaxine pretreatment remained generally similar to that observed during placebo treatment.

### Effects on N-demethylation

Pretreatment with duloxetine increased exposure to M2 (Figure 1, Table 1). Compared with placebo, the GMR for M2 AUC_0–∞_ was 2.90 (90% CI 2.52–3.32), corresponding to mean AUC_0–∞_ values of 656 ± 851 ng·h·ml⁻¹ and 310 ± 588 ng·h·ml⁻¹ during duloxetine and placebo treatment, respectively. M2 peak concentrations were also higher during duloxetine pretreatment (C_max_ GMR 1.86, 90% CI 1.62–2.12). In addition, M2 elimination half-life was prolonged (GMR 1.33, 90% CI 1.24–1.42).

Venlafaxine produced qualitatively similar but smaller changes. Compared with placebo, the GMR for M2 AUC_0–∞_ was 1.42 (90% CI 1.23–1.63) and the GMR for M2 C_max_ was 1.34 (90% CI 1.17–1.53). No appreciable change in M2 elimination half-life was observed (GMR 1.00, 90% CI 0.94–1.08). As shown in Figure 2, increased M2 exposure during duloxetine pretreatment was observed across most participants. Venlafaxine was associated with a smaller increase in M2 exposure, although the direction of change was generally consistent among participants.

### Metabolite-to-parent exposure ratios

Duloxetine markedly reduced the M1-to-tramadol exposure ratio. The mean M1-to-tramadol AUC ratio decreased from 0.36 ± 0.12 during placebo treatment to 0.20 ± 0.05 during duloxetine pretreatment, corresponding to a GMR of 0.58 (90% CI 0.52–0.65). In contrast, duloxetine increased the M2-to-tramadol exposure ratio. The mean M2-to-tramadol AUC ratio increased from 0.18 ± 0.22 during placebo treatment to 0.30 ± 0.27 during duloxetine pretreatment, corresponding to a GMR of 1.90 (90% CI 1.71–2.11). Metabolite-to-parent exposure ratios are shown in Figure 3 and summarized in Table 1.

**Figure 3.**
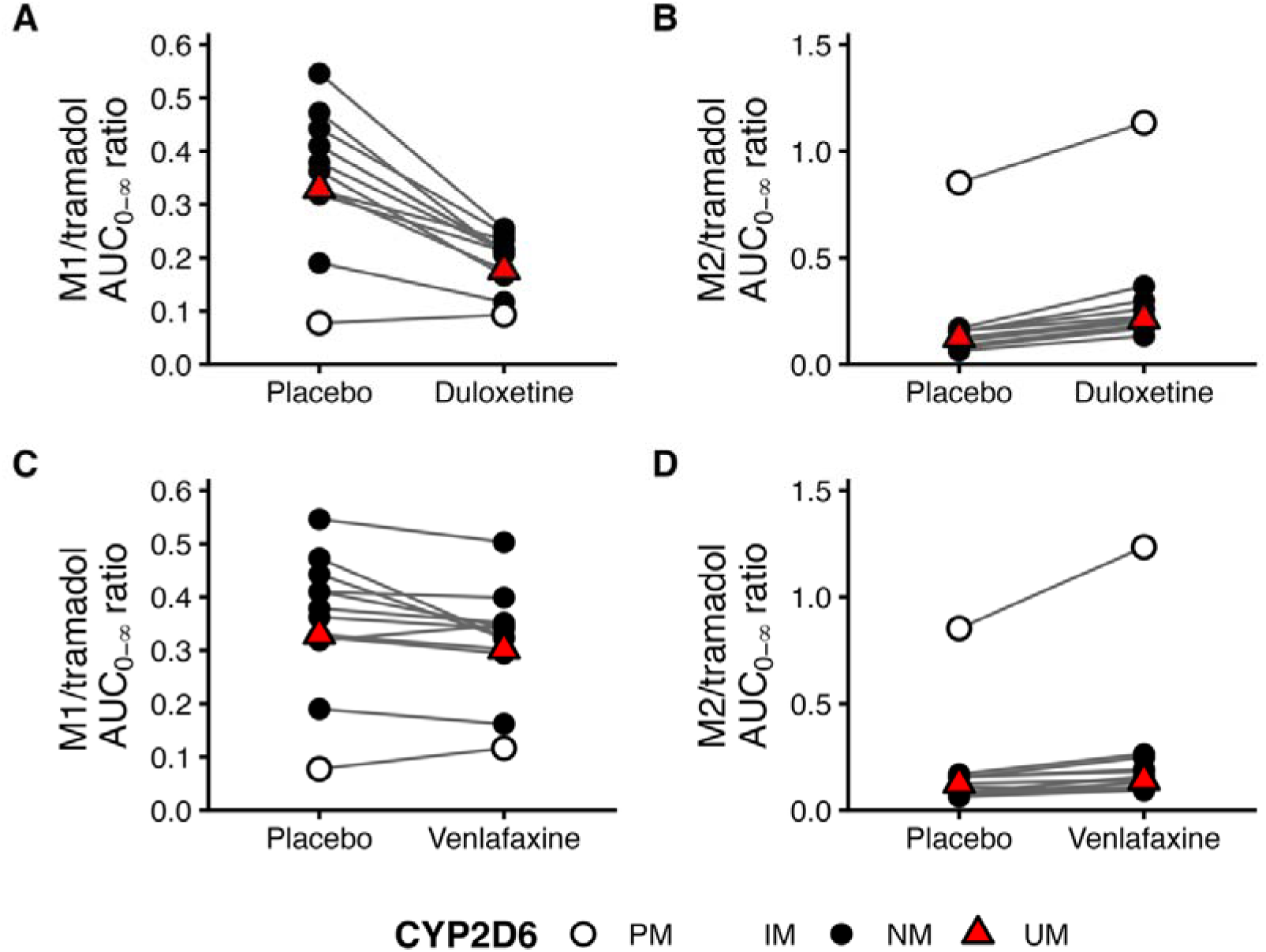
Effects of duloxetine and venlafaxine on metabolite-to-parent exposure ratios after administration of tramadol. Individual values are shown for the AUC M1/AUC tramadol (A and C) and AUC M2/AUC tramadol (B and D) ratios during placebo, duloxetine, and venlafaxine pretreatment. Participants are grouped according to CYP2D6 phenotype.

Venlafaxine produced smaller changes in metabolite-to-parent ratios. The M1-to-tramadol AUC ratio was similar to placebo (GMR 0.92, 90% CI 0.83–1.03), whereas the M2-to-tramadol AUC ratio was moderately increased (GMR 1.36, 90% CI 1.23–1.52). The individual participant data shown in Figure 3 demonstrate that the decrease in the M1-to-tramadol ratio and the increase in the M2-to-tramadol ratio during duloxetine pretreatment were observed consistently across most participants. Corresponding changes during venlafaxine pretreatment were smaller.

### Pharmacodynamic effects

Following tramadol administration, subjective drug effect ratings increased during the first hours after dosing and gradually declined thereafter, with broadly similar profiles across the three pretreatment phases.

In the AUEC_0–12_ analysis, no statistically significant differences were observed between either active pretreatment and placebo for subjective drug effect, Digit Symbol Substitution Test performance, cold pain threshold, or cold pain intensity, with all Tukey-adjusted pairwise p-values >0.05. The geometric mean ratios for duloxetine versus placebo were 1.11 (90% CI 0.79–1.56) for DRG, 1.01 (0.97–1.05) for DSST, 0.97 (0.65–1.43) for CPT, 1.05 (0.80–1.37) for CPI30, and 1.08 (0.92–1.26) for CPI60. Corresponding GMRs for venlafaxine versus placebo were 1.45 (1.04–2.03), 0.98 (0.94–1.02), 0.96 (0.64–1.42), 0.95 (0.73–1.24), and 0.97 (0.83–1.13), respectively. Overall, pharmacodynamic responses showed substantial interindividual variability and extensive overlap between pretreatment phases (Table 2).

**Table 2.** Pharmacodynamic effects of tramadol during placebo, duloxetine, and venlafaxine pretreatment. No statistically significant differences were observed between treatment phases.

| **Parameter** | **AUEC<sub>0–12</sub>** |  | **p value** | **AUEC<sub>0–12</sub>** | **p value** | **Geometric mean ratio (90% CI)** |  |
|  | **Placebo** | **Duloxetine** |  | **Venlafaxine** |  | **Duloxetine / Placebo** | **Venlafaxine / Placebo** |
|---|---|---|---|---|---|---|---|
| DRG | 286.5 (158.7) | 328.8 (211.9) | 0.855 | 393.7 (200.3) | 0.163 | 1.11 (0.79, 1.56) | 1.45 (1.04, 2.03) |
| DSST | 1848.3 (250.8) | 1864.2 (227.9) | 0.906 | 1807.3 (227.8) | 0.684 | 1.01 (0.97, 1.05) | 0.98 (0.94, 1.02) |
| CPT | 267.0 (185.5) | 223.1 (157.4) | 0.987 | 225.9 (168.6) | 0.980 | 0.97 (0.65, 1.43) | 0.96 (0.64, 1.42) |
| CPI30 | 284.5 (213.7) | 294.4 (221.1) | 0.947 | 288.5 (217.5) | 0.937 | 1.05 (0.80, 1.37) | 0.95 (0.73, 1.24) |
| CPI60 | 564.5 (278.5) | 590.7 (247.7) | 0.710 | 561.3 (288.0) | 0.936 | 1.08 (0.92, 1.26) | 0.97 (0.83, 1.13) |

Pharmacodynamic effects were summarised as area under the effect–time curve from 0 to 12 h (AUEC<sub>0–12</sub>). Calculated by the linear trapezoidal rule. Results are presented as arithmetic mean (SD). Geometric mean ratios (GMRs) and 90% confidence intervals (CI) were estimated using linear mixed-effects models.
AUEC□–□□**, a**rea under the effect–time curve from 0 to 12 h, DRG, subjective drug effect rating; DSST, Digit Symbol Substitution Test; CPT, cold pain threshold; CPI30, cold pain intensity at 30 s; CPI60, cold pain intensity at 60 s.

## DISCUSSION

In this randomised placebo-controlled crossover study, duloxetine produced a clear change in tramadol disposition, whereas venlafaxine had negligible effect on parent tramadol exposure or CYP2D6-mediated O-demethylation. Duloxetine increased tramadol AUC_0–∞_ by 53%, reduced the M1-to-tramadol AUC ratio by 42%, and increased the M2-to-tramadol AUC ratio by 90%. This pattern is consistent with inhibition of CYP2D6-mediated tramadol bioactivation and redistribution of metabolism towards N-demethylation. Venlafaxine did not materially alter tramadol AUC_0–∞_ or the M1-to-tramadol AUC ratio, although M2 exposure and the M2-to-tramadol AUC ratio increased modestly. Despite the marked pharmacokinetic effects by duloxetine, no statistically significant differences were detected in the pharmacodynamic AUEC0–12 endpoints.

Duloxetine findings are consistent with CYP2D6 inhibition causing phenoconversion. CYP2D6 activity is a major determinant of tramadol bioactivation to O-desmethyltramadol, and reduced CYP2D6 function is associated with lower M1 formation and greater exposure to parent tramadol (Crews et al., 2021). In the present study, the increase in parent-drug exposure occurred together with a marked decrease in the M1-to-tramadol AUC ratio and an increase in the M2-to-tramadol AUC ratio. The metabolite-to-parent ratios are particularly informative because the opposing changes in the O- and N-demethylation pathways provide a pathway-specific metabolic signature rather than evidence based on parent-drug exposure alone. A similar reduction in CYP2D6-mediated tramadol bioactivation has been reported with stronger CYP2D6 inhibitors, including paroxetine and terbinafine (Laugesen et al., 2005; Saarikoski et al., 2015).

The magnitude and pattern of the interaction also place duloxetine within the spectrum of previously described tramadol drug interactions. Rifampicin reduced exposure to both tramadol and M1 through enzyme induction (Saarikoski et al., 2013), whereas terbinafine markedly impaired M1 formation through potent CYP2D6 inhibition (Saarikoski et al., 2015). Celecoxib produced a considerably smaller reduction in CYP2D6-mediated tramadol bioactivation (Saarikoski et al., 2026), and ticlopidine affected tramadol disposition through more than one metabolic pathway (Hagelberg et al., 2013). Against this background, the present duloxetine interaction shows a coherent CYP2D6-inhibition pattern, but it is less appropriately interpreted as a general change in tramadol clearance alone.

The contrast between duloxetine and venlafaxine is consistent with their known CYP2D6 inhibition profiles. Duloxetine has been shown to increase exposure to the CYP2D6 probe substrate desipramine approximately threefold and was considered a moderate CYP2D6 inhibitor (Skinner et al., 2003; Knadler et al., 2011). Venlafaxine, in contrast, has shown little clinically relevant inhibition of CYP2D6 in phenotyping studies (Alfaro et al., 2000; Ereshefsky and Dugan, 2000). Correspondingly, venlafaxine did not materially change tramadol exposure or the M1-to-tramadol AUC ratio in the present study. The direct comparison between active pretreatments further showed 47% higher tramadol AUC_0–∞_ with duloxetine, whereas M1 AUC_0–∞_ did not differ significantly between the two pretreatments. The increase in M2 exposure and the M2-to-tramadol ratio with venlafaxine indicates that its effects on tramadol disposition were not entirely absent, but they did not reproduce the CYP2D6-inhibition pattern observed with duloxetine.

The pharmacodynamic findings should be interpreted separately from the clear pharmacokinetic interaction. None of the five AUEC0–12 endpoints differed significantly between duloxetine and placebo or between venlafaxine and placebo after adjustment for pairwise comparisons. The study was small and was not designed to establish clinical analgesic equivalence between the pretreatments. Moreover, tramadol has both opioid and monoaminergic actions (Raffa et al., 1992; Grond and Sablotzki, 2004), and parent tramadol itself contributes to its pharmacological effects (Crews et al., 2021). The present data therefore show that the pharmacokinetic changes produced by duloxetine were not accompanied by detectable changes in these experimental pharmacodynamic measures; they do not establish that the interaction is pharmacodynamically irrelevant in patients.

The clinical relevance of the interaction cannot be determined directly from this single-dose study in healthy volunteers. Nevertheless, observational data provide complementary evidence that CYP2D6 inhibition may impair pain control during treatment with CYP2D6-dependent opioids. In a retrospective cohort, patients receiving hydrocodone, tramadol, or codeine together with CYP2D6-inhibiting antidepressants had more pain-related emergency department visits than those receiving other antidepressants (Nahid et al., 2024). A subsequent cohort study in older nursing home residents likewise associated CYP2D6-inhibiting antidepressants with worse pain-related outcomes after initiation of CYP2D6-metabolized opioids (Wei et al., 2025). These observational findings do not establish causality for the duloxetine–tramadol interaction specifically, but they support the potential clinical relevance of inhibitor-induced phenoconversion. Increased exposure to parent tramadol may also increase monoaminergic drug burden, but serotonin syndrome was not assessed in this study (Park et al., 2014; Nelson and Philbrick, 2012). The present findings support a lower potential for a CYP2D6-mediated pharmacokinetic interaction with venlafaxine than with duloxetine, but do not establish a difference in adverse-effect risk.

CYP2D6 genotype provides an additional context for interpreting drug-induced inhibition. Genetic variation and CYP2D6 inhibitors can both reduce CYP2D6 activity, and genotype alone may therefore not reflect metabolic activity during concomitant treatment (Crews et al., 2021; Shah and Smith, 2015; Nahid and Johnson, 2022). Figure 2 illustrates substantial between-subject differences in tramadol and metabolite exposure, but the present study included only one poor metaboliser and one ultrarapid metaboliser and was not designed to test genotype-by-treatment interactions. The data therefore support CYP2D6 phenoconversion as a mechanistic interpretation of the duloxetine interaction, but do not establish whether its magnitude differs between CYP2D6 genotype groups.

The randomised crossover design, placebo control, intensive pharmacokinetic sampling, and simultaneous measurement of tramadol and both major metabolites are important strengths of the study. Each participant served as their own control, reducing the influence of between-subject variability on treatment comparisons. The main limitations are the small sample of 12 healthy volunteers and evaluation of a single 50-mg tramadol dose. The CYP2D6 phenotype distribution was dominated by normal metabolisers, precluding genotype-specific inference. The pharmacodynamic analyses were exploratory and may have had limited sensitivity to modest treatment effects; experimental pain and psychomotor endpoints in healthy volunteers also cannot be assumed to represent analgesic responses during clinical treatment.

In conclusion, duloxetine substantially altered tramadol metabolism in a pattern consistent with CYP2D6 inhibition: exposure to parent tramadol increased, the M1-to-tramadol AUC ratio decreased, and the M2-to-tramadol AUC ratio increased. Venlafaxine had negligible effect on parent tramadol exposure or the M1-to-tramadol AUC ratio, although smaller changes were observed in the N-demethylation pathway. These pharmacokinetic differences were not accompanied by statistically significant changes in the measured pharmacodynamic endpoints. The findings demonstrate that duloxetine and venlafaxine differ in their effects on tramadol disposition and support consideration of drug-induced CYP2D6 phenoconversion when tramadol is used with CYP2D6-inhibiting antidepressants.

## Acknowledgements

We thank Mrs. Elina Kahra (medical laboratory technologist, Clinical Pharmacology, TYKSLAB), Hospital District of Southwest Finland, Turku, Finland) and Mr. Jouko Laitila (laboratory technician, Department of Clinical Pharmacology, University of Helsinki, Helsinki, Finland) for their skilful technical assistance.

## Funding

This was a non-commercial, investigator-initiated study, and it has not received any funding from the industry. TI Saari was supported by a governmental research grant (#13821) from the Hospital District of South-West Finland, Finland.

## Conflict of interest statement

This study was a non-commercial, investigator-initiated trial and has not received any funding from the industry. The authors declare that they have no conflicts of interest.

## Data availability statement

The data that support the findings of this study are available on request from the corresponding author. The data are not publicly available due to privacy or ethical restrictions.

## Notes

### Competing Interest Statement

The authors have declared no competing interest.

### Clinical Trial

NCT01443520

